# Impact of missing data imputation on the structure of real-world clinical datasets: a comparison of median, k-nearest neighbours, and MICE

**DOI:** 10.64898/2026.12.21.26371149

**Authors:** Karol De Aguiar Quevedo, Alilis Fontana Bellorín, Carlos Jordá Aragón, Cristóbal Aguilar-Gallardo

## Abstract

Missing data are pervasive in clinical registries and electronic health records, and single-value imputation remains common for simplicity. Replacing missing values with a single value is not statistically neutral and alters the distribution and dispersion of the completed data. We quantified statistical changes associated with median imputation in two clinical cohorts, compared with k-nearest neighbours (KNN) and multiple imputation by chained equations with predictive mean matching (MICE/PMM).

We analysed a lung transplantation cohort (n=408; 52 quantitative variables; 0.2 to 77.9% missingness) and a public myocardial infarction cohort (n=1,700; 11 quantitative variables; 0.47 to 63.29% missingness), assessing univariate (mean, median, SD, IQR, Kolmogorov-Smirnov D) and multivariate correlation-structure changes relative to observed data.

Median imputation showed the largest univariate departures in both cohorts (mean IQR change 26.19% / 27.60%; mean D 0.0763 / 0.1080), versus KNN (10.74% / 11.50%; 0.0362 / 0.0436) and MICE/PMM (3.14% / 1.66%; 0.0188 / 0.0091). Correlation-structure changes were less consistent, with no method uniformly closest to observed data.

Median imputation was associated with consistent univariate changes across two distinct datasets, while KNN and MICE/PMM produced different patterns. Imputation is an analytical decision, not a neutral step: since true values are unknown, similarity to observed data is not accuracy, and no method is shown superior.

## 1. Introduction

Missing data are a persistent feature of clinical and biomedical research, arising from incomplete data entry, missed assessments, equipment failure, loss to follow-up, non-response, or fields that are routinely left blank in clinical registries and electronic health records. The amount and pattern of missingness can materially affect the validity, precision, and reproducibility of downstream statistical analyses, and inadequate handling of missing values is a well-documented source of bias and reduced statistical power in observational research (Newgard and Lewis 2015).

Methodological frameworks for the principled handling of missing data have been available for decades, including the classification of missingness mechanisms as missing completely at random (MCAR), missing at random (MAR), and missing not at random (MNAR), together with corresponding analytical recommendations (Jakobsen et al. 2017; Little and Rubin 2019). Despite this guidance, simple single-imputation strategies such as mean or median substitution remain commonly used in applied research, largely because of their conceptual simplicity, minimal computational requirements, and straightforward implementation (Heymans and Twisk 2022; Jakobsen et al. 2017; Newgard and Lewis 2015). However, replacing all missing observations in a variable with a single central value is not statistically neutral. By introducing an artificial concentration of observations around that value, single-value substitution can alter the marginal distribution and measures of dispersion and may also affect relationships between variables (de Goeij et al. 2013; Jakobsen et al. 2017; Little and Rubin 2019). These consequences are particularly relevant when the completed dataset is subsequently used for descriptive, exploratory, or model-based analyses.

Multiple imputation provides a more comprehensive framework for handling missing data by representing uncertainty about the missing values through multiple completed datasets. Multiple imputation by chained equations (MICE), implemented through fully conditional specification with univariate imputation models such as predictive mean matching (PMM), is widely used for this purpose (van Buuren and Groothuis-Oudshoorn 2011). When used for statistical inference, estimates obtained from the multiply imputed datasets can be combined using Rubin’s rules to incorporate both within- and between-imputation uncertainty (Little and Rubin 2019; van Buuren and Groothuis-Oudshoorn 2011). However, implementation requires several analytical decisions, including specification of appropriate conditional models and predictors, selection of the number of imputations and iterations, and assessment of convergence and diagnostic information. The validity and behaviour of the resulting imputations therefore depend not only on the multiple-imputation framework itself but also on appropriate model specification and implementation (Deng et al. 2016; Jakobsen et al. 2017; Junaid et al. 2025; van Buuren and Groothuis-Oudshoorn 2011).

K-nearest neighbours (KNN) imputation provides a conceptually different, similarity-based, non-parametric approach. Originally applied to missing-value estimation in high-dimensional biological data (Jadhav, Pramod, and Ramanathan 2019; Troyanskaya et al. 2001), KNN imputes missing observations using information from cases considered similar according to a multivariate distance measure. Unlike global single-value substitution, the imputed value therefore depends on the characteristics of neighbouring observations. Its implementation requires decisions regarding the number of neighbours, the distance metric, variable scaling, and the variables used to define similarity, but does not require specification of a separate conditional regression model for each incomplete variable. KNN has subsequently been evaluated in a range of biomedical and clinical datasets, with performance varying according to data structure, missingness patterns, and implementation choices (Donders et al. 2006; Hegde et al. 2019; Joel, Doorsamy, and Paul 2025; Li et al. 2024; Luo 2022; Sterne et al. 2009).

Although the statistical limitations of simple single-value imputation are well recognised, there remains practical value in quantifying the changes associated with its application in real-world clinical datasets. Much of the comparative imputation literature focuses on recovery of artificially deleted values or downstream predictive performance (Li et al. 2024; Luo 2022), whereas completed datasets are also routinely used for descriptive epidemiology, exploratory analyses, correlation assessment, and subsequent statistical modelling. Understanding how imputation strategies alter distributional and multivariate characteristics is therefore relevant independently of their performance for any predictive model. Importantly, when naturally missing values are analysed, the observed data do not constitute a known complete-data distribution; consequently, similarity to the observed values should be interpreted as a descriptive property rather than evidence of imputation accuracy.

We therefore designed this study to quantify the statistical changes associated with median imputation in two independent real-world clinical cohorts, focusing on univariate descriptive characteristics, empirical distributions, and correlation structure. KNN and MICE/PMM were applied in parallel as conceptually distinct imputation strategies to contextualise the changes observed with median substitution. The study was designed as a comparison of completed-data characteristics rather than a validation of imputation accuracy. Accordingly, it does not seek to identify a universally superior imputation method, but to illustrate that the choice of imputation strategy can materially influence the statistical characteristics of completed clinical datasets.

## 2. Materials and methods

### 2.1. Study design and rationale

A methodological study was conducted to quantify the statistical changes associated with median substitution, a commonly used simple single-imputation strategy, in incomplete clinical datasets. Two independent observational datasets from different medical domains were analysed to assess whether the observed patterns of change were consistent across different sample sizes, variable compositions, and missing-data profiles.

Median imputation was the primary method under evaluation. Two additional imputation strategies were applied in parallel to contextualise the changes associated with median substitution: k-nearest neighbours (KNN), as a similarity-based non-parametric approach, and multiple imputation by chained equations with predictive mean matching (MICE/PMM), as a model-based stochastic approach (van Buuren and Groothuis-Oudshoorn 2011). These methods were selected to represent conceptually distinct strategies for handling missing quantitative data rather than to establish a ranking of imputation performance. Comparisons focused on changes in univariate descriptive characteristics, empirical distributions, and correlation structure relative to the observed-data reference. Because the true values of naturally missing observations were unavailable, these comparisons were considered descriptive and were not interpreted as measures of imputation accuracy.

### 2.2. Data sources

#### 2.2.1. Primary dataset: lung transplantation cohort

The primary dataset comprised a retrospective, single-centre cohort of 408 lung transplant recipients treated at a tertiary referral centre. The original database included 193 variables, comprising demographic characteristics, pre-transplant clinical data, donor information, intraoperative variables, postoperative outcomes, and follow-up data. After preprocessing, the analytical dataset contained 408 observations and 191 variables, including 66 numeric variables, of which 52 contained at least one missing observation and were included in the imputation analysis. Missingness among these 52 variables ranged from 0.2% to 77.9%.

#### 2.2.2. Secondary dataset: acute myocardial infarction cohort

The secondary dataset was a publicly available cohort of patients with acute myocardial infarction complications (Golovenkin et al. 2020), comprising 1,700 observations. After preprocessing and restoration of variable coding according to the original data dictionary, 94 variables were identified as quantitative. One quantitative variable (serum creatine phosphokinase [CPK]) had more than 80% missing values and was excluded according to the prespecified preprocessing criterion. The final analytical dataset therefore contained 94 variables, comprising 11 quantitative variables and 83 categorical or ordinal variables. All 11 quantitative variables contained at least one missing observation and were included in the imputation analysis; missingness ranged from 0.47% to 63.29%. This dataset was used as an independent replication cohort to assess whether similar patterns of statistical change were observed in a different clinical domain and sample size.

### 2.3. Data preprocessing

Preprocessing procedures were standardised across both datasets. Variables used exclusively as patient identifiers were removed before analysis. A predefined exclusion threshold of >80% missingness was applied to quantitative variables to avoid imputing variables with very limited observed information. In the lung transplantation cohort, this criterion resulted in the exclusion of one quantitative variable. In the myocardial infarction cohort, one quantitative variable (serum creatine phosphokinase [CPK]), with 99.76% missingness, was excluded. The remaining quantitative variables had missingness proportions ranging from 0.25% to 77.94% in the lung transplantation cohort and from 0.47% to 63.29% in the myocardial infarction cohort.

Categorical and ordinal variables were retained in both datasets but were not subjected to imputation. Missing values in these variables were recoded as an additional category labelled “Unknown”. This recoding was used to retain these observations in the analytical datasets and should not be interpreted as recovery of the original missing categories. The specific use of categorical, ordinal, and quantitative variables by each imputation method is described in Section 2.6.

### 2.4. Variable selection for the comparative evaluation

The comparative evaluation was restricted to quantitative variables containing at least one missing observation in each dataset (52 of 66 quantitative variables in the lung transplantation cohort and all 11 quantitative variables in the myocardial infarction cohort). These variables constituted the targets of the imputation analysis and were subsequently evaluated in terms of changes in univariate descriptive characteristics, empirical distributions, and correlation structure relative to the observed-data reference. Categorical and ordinal variables were not included as targets of the comparative evaluation.

### 2.5. Assessment of the missing-data mechanism

Missingness was initially characterised by calculating the number and proportion of missing observations for each quantitative variable. Missingness profiles were summarised in tabular form and graphically displayed for both datasets.

Little’s test for Missing Completely at Random (MCAR) (Little 1988; Little and Rubin 2002) was applied to assess whether the observed missing-data patterns were compatible with the MCAR assumption. The test was implemented using the *naniar* package in R. A statistically significant result (*p* < 0.05) was interpreted as evidence against MCAR. Rejection of MCAR was not interpreted as evidence for a specific alternative missing-data mechanism.

No formal distinction between Missing at Random (MAR) and Missing Not at Random (MNAR) was attempted, as these mechanisms cannot be distinguished from the observed data alone without additional assumptions or external information. Accordingly, the descriptive comparisons reported in this study do not assume that rejection of MCAR establishes either MAR or MNAR (Jakobsen et al. 2017; Little and Rubin 2019; van Ginkel et al. 2020).

### 2.6. Imputation methods

Three conceptually distinct imputation strategies were applied.

#### 2.6.1. Median imputation

For each quantitative variable, missing values were replaced by the median of the observed values for that variable. This deterministic single-value approach was treated as the primary method under evaluation, representing the simple imputation strategy whose statistical consequences were the main focus of the study (Jakobsen et al. 2017; Newgard and Lewis 2015).

#### 2.6.2. K-nearest neighbours (KNN) imputation

KNN imputation was performed using the kNN() function from the *VIM* package (version 6.2.2; Kowarik and Templ 2016), with k = 5. Only quantitative variables containing missing values were specified as imputation targets, while the full analytical dataset was supplied for distance calculation. Under the default *VIM* implementation, all variables were therefore available for distance computation using its Gower-based distance framework, with quantitative variables standardised by their range (methodStand = “range”). For each missing quantitative value, the imputed value was obtained as the median of the five nearest neighbours (numFun = median); distance weighting was not applied (weightDist = FALSE). Previously imputed values were allowed to contribute to subsequent distance calculations (useImputedDist = TRUE), and auxiliary imputation-indicator variables were disabled (imp_var = FALSE).

#### 2.6.3. Multiple imputation by chained equations (MICE) with PMM

Multiple imputation was performed using MICE under a fully conditional specification, implemented with the *mice* package in R (version 3.17.0; van Buuren and Groothuis-Oudshoorn 2011). Imputation was restricted to quantitative variables, and categorical and ordinal variables were not included as predictors in the MICE models. Predictive mean matching (PMM) was used as the univariate imputation method for all quantitative variables containing missing values, with five candidate donors (donors = 5) and type-1 matching (matchtype = 1) (van Buuren and Groothuis-Oudshoorn 2011; van Ginkel et al. 2020).

Predictor matrices were constructed separately for each cohort using quickpred() and the quantitative variables available in each dataset. Predictor selection required a minimum proportion of usable cases of 0.25 (minpuc = 0.25). The minimum correlation threshold was set at 0.15 in the lung transplantation cohort (mincor = 0.15) and 0.05 in the myocardial infarction cohort (mincor = 0.05). The resulting predictor matrices included 1 to 29 predictors per imputation target (median, 16) in the lung transplantation cohort and 4 to 8 predictors per target (median, 5) in the myocardial infarction cohort. Twenty multiply imputed datasets (m = 20) were generated using 20 iterative cycles (maxit = 20) and a fixed random seed (seed = 123).

Convergence was assessed across iterations, and the imputation procedures completed without logged events in either cohort. The resulting completed datasets contained no remaining missing values in the quantitative imputation targets. For the descriptive comparisons in this study, each evaluation metric described in Section 2.7 was calculated separately in each of the 20 complete datasets and subsequently summarised across imputations. This use of MICE was intended to characterise the variability and statistical properties of MICE-completed datasets; it does not constitute an evaluation of the inferential performance of multiple imputation, for which parameter estimates and their uncertainty would ordinarily be combined using Rubin’s rules (Rubin 1987; van Buuren and Groothuis-Oudshoorn 2011).

### 2.7. Evaluation of statistical changes following imputation

Changes associated with each imputation method were assessed by comparing the statistical characteristics of each completed dataset with those of the corresponding observed-data reference using several complementary approaches. For median and KNN imputation, each metric was calculated directly on the single completed dataset produced by that method. For MICE/PMM, each metric was calculated separately in each of the 20 completed datasets and subsequently summarised across imputations, as described in Section 2.6.3.

An important interpretive caveat applies to all comparisons. The observed data serves as the descriptive reference throughout the evaluation, and the metrics quantify how much the statistical characteristics of the completed datasets differ from those calculated using the available observed values. If missingness is MAR, the observed values for a given variable may constitute a selected subset of the underlying complete data, because the probability of that variable being observed may depend on other observed information. Consequently, a method that changes the marginal distribution after imputation is not necessarily performing poorly, as such changes may reflect information provided by observed covariates about individuals with missing values. Conversely, close agreement with the observed-data distribution does not necessarily indicate more accurate imputation. The metrics reported here should therefore be interpreted as measures of departure from the observed-data reference rather than as measures of recovery of the true complete-data distribution, which is unknown. This distinction is further addressed in the limitations section (Section 4.4).

#### 2.7.1. Univariate distributions (primary assessment)

For each quantitative variable and each imputation method, four descriptive statistics, mean, median, standard deviation, and interquartile range (IQR), were calculated using the observed values and the corresponding completed dataset. The absolute relative change in each statistic was calculated as:

*Absolute relative change (%) = 100 × |S_completed − S_observed| / |S_observed|*

where S denotes the corresponding descriptive statistic. Absolute relative changes were subsequently summarised across variables. For MICE/PMM, these calculations were performed separately in each of the 20 completed datasets and then summarised across imputations.

Distributional change was additionally assessed using the two-sample Kolmogorov-Smirnov statistic (*D*), which quantifies the maximum absolute difference between the empirical cumulative distribution functions of the observed and completed data. The statistic ranges from 0 to 1, with lower values indicating greater similarity to the observed-data reference distribution. The *D* statistic, rather than the KS p-value, was used because the objective was to quantify the magnitude of distributional departure rather than to test the null hypothesis of identical distributions. For each method and cohort, the mean, median, first quartile (Q1), third quartile (Q3), minimum, and maximum *D* statistics across variables were summarised. For MICE/PMM, *D* was calculated separately in each of the 20 complete datasets and averaged within each variable before summarisation across variables.

Representative density plots were generated for variables with low, moderate, and high proportions of missing data in each cohort to illustrate the distributional changes associated with the three imputation strategies.

#### 2.7.2. Multivariate correlation structure (secondary assessment)

For each cohort, Pearson correlation matrices were calculated among the quantitative variables containing missing data using (i) the observed data, with pairwise complete observations, and (ii) the corresponding completed datasets. Similarity between the observed-data reference and completed-data correlation structures was quantified by calculating the Pearson correlation between the vectorised upper-triangular elements of the corresponding correlation matrices (matrix *r*). The mean absolute difference (MAE), root mean square difference (RMSE), and maximum absolute difference between corresponding correlation coefficients were also calculated, with lower values indicating smaller departures from the observed-data reference structure. For MICE/PMM, these metrics were calculated separately in each of the 20 completed datasets and subsequently averaged across imputations.

The pairwise-complete correlation matrix used as the observed-data reference has important limitations. Each correlation coefficient may be estimated from a different subset of patients, and coefficients involving highly incomplete variables may be based on smaller and potentially selected samples. Depending on the missing-data mechanism, pairwise-complete correlations may themselves be biased, and the resulting correlation matrix is not guaranteed to be positive semidefinite. Agreement with this matrix should therefore be interpreted as similarity to the observed-data reference correlation structure rather than as recovery of the true population correlation structure.

#### 2.7.3. Comparison across datasets

Findings from the two independent cohorts were compared descriptively to assess the consistency of the observed patterns of statistical change across different clinical settings and missing-data profiles. The comparison focused on the direction and relative magnitude of changes associated with the three imputation strategies in each cohort. No formal statistical test was performed to compare the magnitude of these changes between datasets.

### 2.8. Statistical software

All analyses were performed using R version 4.3.2 and RStudio version 2026.05.0+218 (R Foundation for Statistical Computing, Vienna, Austria). Data manipulation and preprocessing were conducted using the *tidyverse* ecosystem (version 2.0.0), with *janitor* (version 2.2.0) used for variable-name standardisation. Missing-data characterisation and Little’s MCAR test was performed using *naniar* (version 1.0.0). Median imputation was implemented using base R functions, KNN imputation was performed using the *VIM* package (version 6.2.2; Kowarik and Templ 2016), and multiple imputation by chained equations with predictive mean matching were implemented using the *mice* package (version 3.17.0; van Buuren and Groothuis-Oudshoorn 2011). Descriptive statistics, correlation analyses, and graphical representations were generated using standard R functions and the *ggplot2* package.

## 3. Results

### 3.1. Dataset characteristics and missing-data patterns

The characteristics of both analytical datasets are summarised in Table 1. The lung transplantation cohort comprised 408 patients and 191 variables after preprocessing, including 66 quantitative variables. Of these, 52 (78.8%) contained at least one missing observation and were included in the imputation analysis. Among these variables, missingness ranged from 0.2% to 77.9%, with pulmonary artery systolic pressure measured by echocardiography showing the highest proportion of missing values. Ten quantitative variables had more than 30% missingness. One additional quantitative variable, postoperative ECMO duration, exceeded the predefined 80% missingness threshold and was excluded before imputation.

**Table 1.** Summary of dataset characteristics.

| **Characteristic** | **Lung transplantation** | **Myocardial infarction** |
|---|---|---|
| Patients (n) | 408 | 1700 |
| Total variables after preprocessing | 191 | 94 |
| Quantitative variables | 66 | 12 |
| Quantitative variables with ≥1 missing value | 52 (78.8%) | 11 (91.7%) |
| Range of missingness (%) | 0.25-77.94 | 0.47-63.29 |
| Quantitative variables with >30% missingness | 10 | 2 |
| Little's MCAR test, p-value | p < 0.001 | p < 0.001 |

*MCAR, missing completely at random. A significant Little's test indicates evidence against the MCAR assumption but does not distinguish between MAR and MNAR mechanisms.*

The myocardial infarction cohort comprised 1,700 patients and 94 variables in the final analytical dataset, including 11 quantitative variables. All 11 quantitative variables contained at least one missing observation and were included in the imputation analysis. Missingness ranged from 0.47% to 63.29%, with systolic and diastolic blood pressure at first medical contact showing the highest proportions of missing values. Two quantitative variables had more than 30% missingness. One additional quantitative variable, serum creatine phosphokinase (CPK), had 99.76% missingness and was excluded before imputation according to the predefined >80% threshold.

The distribution of missing values across quantitative variables in both cohorts is shown in Figure 1, and variable-level missing-data profiles are provided in Supplementary Tables S1 and S2.

**Figure 1.**
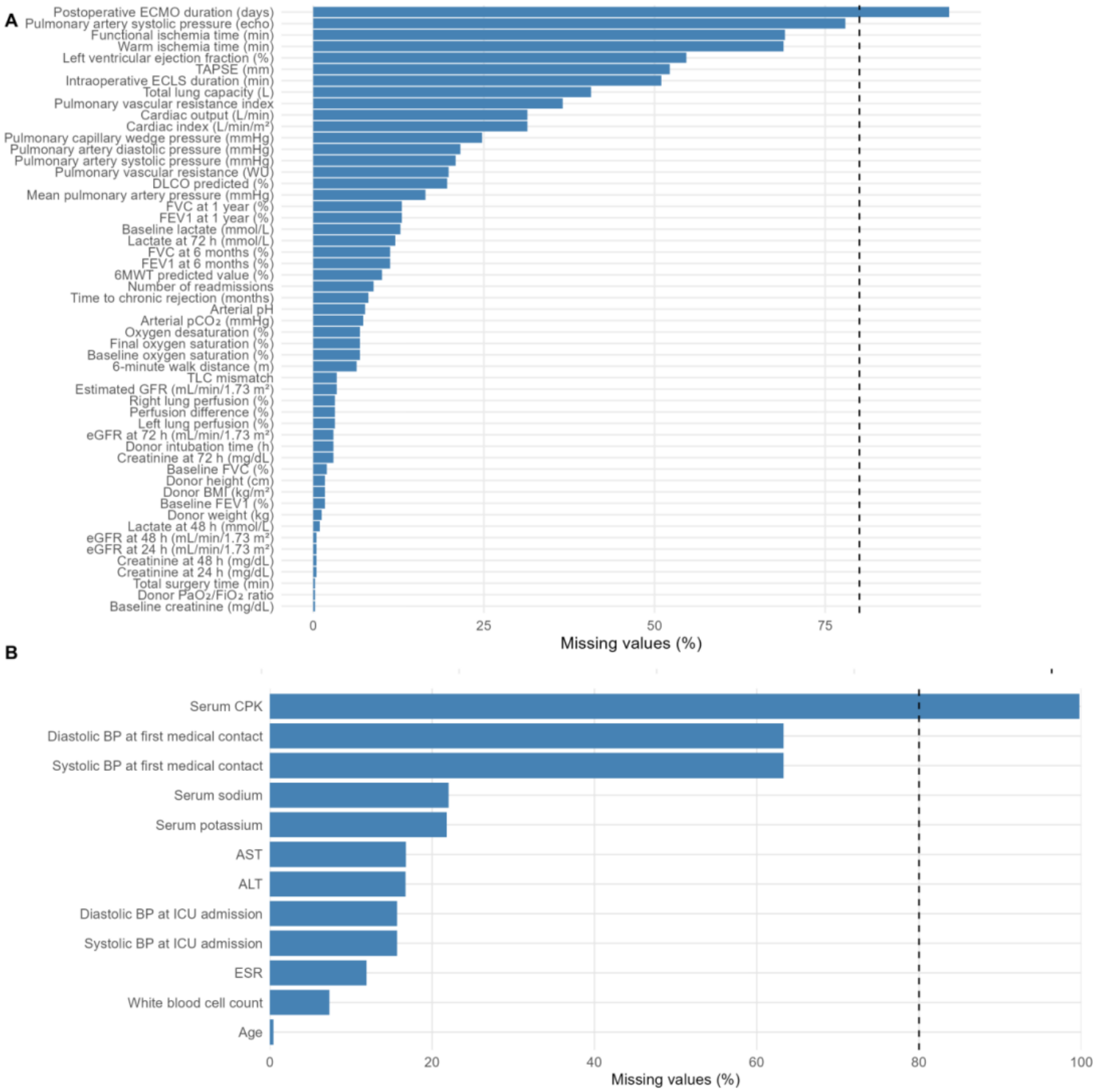
Missingness across numeric variables in the two clinical cohorts. Percentage of missing values across quantitative variables considered during preprocessing in the lung transplantation cohort (A) and the myocardial infarction cohort (B). Variables are ordered by decreasing proportion of missing values within each cohort. Dashed vertical lines indicate the predefined exclusion threshold of 80% missingness; variables exceeding this threshold were excluded from the subsequent imputation analysis.

Little’s MCAR test rejected the MCAR assumption in both datasets (lung transplantation: χ² = 46,697.18, df = 17,433, *p* < 0.001; myocardial infarction: χ² ≈ 503.0, df = 398, *p* < 0.001).

### 3.2. Univariate statistical changes following imputation

#### 3.2.1. Absolute relative changes in descriptive statistics

Mean absolute relative changes in the mean, median, standard deviation, and interquartile range (IQR) are presented in Table 2. In the lung transplantation cohort, median imputation resulted in a mean absolute relative change of 0.00% for the median, 1.19% for the mean, 8.89% for the standard deviation, and 26.19% for the IQR. The corresponding values for KNN were 1.17%, 1.15%, 6.39%, and 10.74%, respectively. For MICE, mean absolute relative changes were 0.88% for the median, 1.11% for the mean, 2.19% for the standard deviation, and 3.14% for the IQR.

**Table 2.** Mean absolute relative change (%) in descriptive statistics after imputation, relative to the observed-data reference.

| **Statistic** | **Lung transplantation** |  |  | **Myocardial infarction** |  |  |
|  | **Median** | **KNN** | **MICE** | **Median** | **KNN** | **MICE** |
|---|---|---|---|---|---|---|
| Mean | 1.19 | 1.15 | 1.11 | 1.29 | 1.13 | 0.38 |
| Median | 0.00 | 1.17 | 0.88 | 0.00 | 0.07 | 0.08 |
| Standard deviation | 8.89 | 6.39 | 2.19 | 13.10 | 9.90 | 1.43 |
| Interquartile range | 26.19 | 10.74 | 3.14 | 27.60 | 11.50 | 1.66 |

*Absolute relative change was calculated as 100 × \|S\_completed − S\_observed\| / \|S\_observed\|, where S denotes the corresponding descriptive statistic. Values represent the mean absolute relative change across quantitative variables with missing data. For MICE, the metric was calculated separately in each of the 20 completed datasets and subsequently averaged. The observed-data statistics are used as descriptive references and should not be interpreted as ground truth. KNN, k-nearest neighbours; MICE, multiple imputation by chained equations using predictive mean matching.*

A similar pattern was observed in the myocardial infarction cohort, particularly for measures of dispersion. Median imputation resulted in mean absolute relative changes of 0.00% for the median, 1.29% for the mean, 13.10% for the standard deviation, and 27.60% for the IQR. The corresponding values for KNN were 0.07%, 1.13%, 9.90%, and 11.50%, respectively. For MICE, mean absolute relative changes were 0.08% for the median, 0.38% for the mean, 1.43% for the standard deviation, and 1.66% for the IQR.

#### 3.2.2. Distribution comparison

Representative density plots comparing the observed-data distributions with those obtained after imputation for variables with low, moderate, and high proportions of missing data are shown in Figure 2. In both cohorts, the distributions obtained with all three imputation methods closely overlapped the observed-data distributions for variables with minimal missingness (baseline serum creatinine, 0.2% missing, and age, 0.5% missing). For variables with moderate and high proportions of missingness, greater differences between the observed- and completed-data distributions were visually apparent. Median imputation showed increased concentration around central values and more pronounced changes in distributional shape for several variables. KNN and MICE produced different patterns of distributional change, with the magnitude and shape of these changes varying across variables and cohorts. Across the 20 MICE-completed datasets, some between-imputation variability was visible.

**Figure 2.**
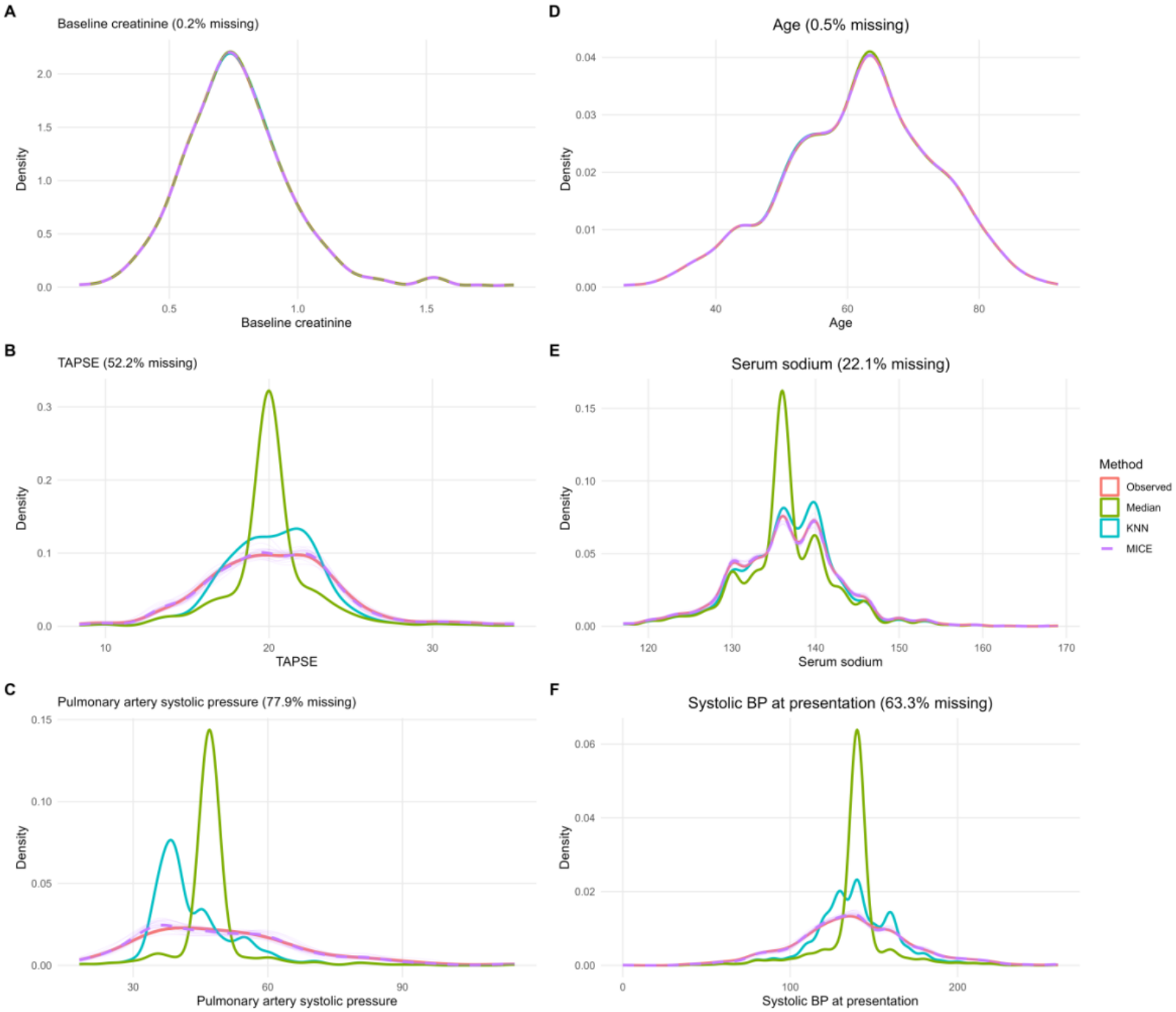
Distributional changes in representative quantitative variables following imputation. Density curves are shown for variables with low, moderate, and high proportions of missing values in the lung transplantation cohort (A-C: baseline creatinine, 0.2% missing; TAPSE, 52.2% missing; pulmonary artery systolic pressure, 77.9% missing) and the myocardial infarction cohort (D-F: age, 0.5% missing; serum sodium, 22.1% missing; systolic blood pressure at presentation, 63.3% missing). The observed-data distribution is shown alongside the distributions obtained after median and KNN imputation. For MICE, faint lines represent the 20 completed datasets, and the highlighted dashed line represents the mean density across imputations. KNN, k-nearest neighbours; MICE, multiple imputation by chained equations using predictive mean matching; TAPSE, tricuspid annular plane systolic excursion.

#### 3.2.3. Kolmogorov-Smirnov analysis

The KS statistic was used to quantify distributional differences between the observed-data reference and the corresponding completed-data distributions for each quantitative variable with missing data. Results for both cohorts are summarised in Table 3.

**Table 3.** Summary of Kolmogorov-Smirnov D statistics by imputation method and cohort.

| **Cohort** | **Method** | **Mean D** | **Median D** | **Q1** | **Q3** | **Min D** | **Max D** |
|---|---|---|---|---|---|---|---|
| Lung transplantation | Median | 0.0763 | 0.0367 | 0.0131 | 0.0997 | 0.0012 | 0.3900 |
|  | KNN | 0.0362 | 0.0162 | 0.0056 | 0.0466 | 0.0015 | 0.2480 |
|  | MICE | 0.0188 | 0.0122 | 0.0057 | 0.0247 | 0.0015 | 0.0734 |
| Myocardial infarction | Median | 0.1080 | 0.0763 | 0.0616 | 0.1040 | 0.0023 | 0.3033 |
|  | KNN | 0.0436 | 0.0309 | 0.0235 | 0.0392 | 0.0017 | 0.1204 |
|  | MICE | 0.0091 | 0.0073 | 0.0062 | 0.0102 | 0.0012 | 0.0195 |

*D statistics quantify the distributional difference between observed values and the corresponding completed-data distribution for each quantitative variable with missing data. Lower values indicate greater similarity to the observed-data reference distribution but should not be interpreted as greater imputation accuracy. For MICE, D was calculated separately for each of the 20 completed datasets and averaged within each variable before summarisation across variables. Q1 and Q3 denote the first and third quartiles, respectively. KNN, k-nearest neighbours; MICE, multiple imputation by chained equations using predictive mean matching.*

In the lung transplantation cohort, median imputation produced a mean KS statistic of 0.0763 (median, 0.0367), compared with 0.0362 (median, 0.0162) for KNN and 0.0188 (median, 0.0122) for MICE. Maximum D statistics were 0.3900, 0.2480, and 0.0734 for median, KNN, and MICE, respectively.

The same ordering of mean and median KS statistics was observed in the myocardial infarction cohort. Mean *D* statistics were 0.1080 for median imputation, 0.0436 for KNN, and 0.0091 for MICE, with corresponding median values of 0.0763, 0.0309, and 0.0073. Maximum *D* statistics were 0.3033, 0.1204, and 0.0195, respectively.

Thus, for this descriptive metric, MICE-completed datasets showed the smallest KS distances from the observed-data reference distributions in both cohorts, followed by KNN and median imputation. These differences indicate relative proximity to the observed-data distributions and should not be interpreted as differences in imputation accuracy.

### 3.3. Multivariate correlation structure

Pairwise Pearson correlation matrices were compared between the observed-data reference and the completed datasets. Table 4 summarises the corresponding similarity and difference metrics for each imputation method.

**Table 4.** Changes in correlation structure after imputation relative to the observed-data reference.

| **Cohort** | **Method** | **Matrix r** | **MAE** | **RMSE** | **Max diff** |
|---|---|---|---|---|---|
| Lung transplantation | Median | 0.979 | 0.0180 | 0.0373 | 0.380 |
|  | KNN | 0.974 | 0.0221 | 0.0396 | 0.377 |
|  | MICE | 0.954 | 0.0313 | 0.0515 | 0.500 |
| Myocardial infarction | Median | 0.978 | 0.0260 | 0.0560 | 0.212 |
|  | KNN | 0.985 | 0.0273 | 0.0493 | 0.173 |
|  | MICE | 0.982 | 0.0332 | 0.0648 | 0.359 |

*Correlation matrices were calculated using Pearson correlation coefficients. For the observed-data reference, correlations were estimated using pairwise complete observations; completed datasets contained no missing values. Matrix r denotes the Pearson correlation between the vectorised upper triangles of the observed-data reference and completed-data correlation matrices; MAE, mean absolute difference; RMSE, root mean square difference; Max diff, maximum absolute difference. For MICE, each metric was calculated separately in each of the 20 completed datasets and values shown are the corresponding means. These metrics quantify departures from the observed-data reference correlation structure and should not be interpreted as recovery of the true correlation structure. KNN, k-nearest neighbours; MICE, multiple imputation by chained equations using predictive mean matching.*

In the lung transplantation cohort, matrix correlations with the observed-data reference were 0.979 for median imputation, 0.974 for KNN, and 0.954 for MICE. The corresponding MAE values were 0.0180, 0.0221, and 0.0313, and RMSE values were 0.0373, 0.0396, and 0.0515, respectively. Maximum absolute differences were 0.380 for median imputation, 0.377 for KNN, and 0.500 for MICE.

In the myocardial infarction cohort, matrix correlations were 0.978 for median imputation, 0.985 for KNN, and 0.982 for MICE. Corresponding MAE values were 0.0260, 0.0273, and 0.0332, while RMSE values were 0.0560, 0.0493, and 0.0648, respectively. Maximum absolute differences were 0.212 for median imputation, 0.173 for KNN, and 0.359 for MICE. Thus, no single method showed uniformly smaller departures across all correlation metrics. In the myocardial infarction cohort, KNN showed the highest matrix correlation and the lowest RMSE and maximum absolute difference, whereas median imputation showed a slightly lower MAE. In the lung transplantation cohort, median imputation showed smaller global departures than KNN according to matrix correlation, MAE, and RMSE, although their maximum absolute differences were similar.

### 3.4. Cross-dataset consistency

Several patterns were consistent across the two independent cohorts despite differences in sample size, clinical domain, number of imputed variables, and missing-data profiles. Median imputation was associated with mean absolute relative changes in the IQR of 26.19% and 27.60% in the lung transplantation and myocardial infarction cohorts, respectively, compared with 10.74% and 11.50% for KNN and 3.14% and 1.66% for MICE. Similarly, mean KS statistics followed the same ordering in both cohorts, with values of 0.0763 and 0.1080 for median imputation, 0.0362 and 0.0436 for KNN, and 0.0188 and 0.0091 for MICE.

Correlation-structure results showed greater variation between cohorts and metrics. In the lung transplantation cohort, median imputation showed smaller global departures than KNN according to matrix correlation, MAE, and RMSE, although maximum absolute differences were similar. In the myocardial infarction cohort, KNN showed the highest matrix correlation and the lowest RMSE and maximum absolute difference, whereas median imputation showed a slightly lower MAE. MICE showed larger departures according to several correlation metrics in both cohorts, despite showing the smallest changes in measures of dispersion and the smallest KS distances from the observed-data distributions.

## 4. Discussion

### 4.1. Median imputation is associated with characteristic changes in univariate data structure

The principal finding of this study was that median imputation was associated with consistent changes in several univariate statistical characteristics relative to the observed-data reference in two independent clinical cohorts. Mean absolute relative changes in the IQR were 26.19% in the lung transplantation cohort and 27.60% in the myocardial infarction cohort, while corresponding changes in the standard deviation were 8.89% and 13.10%, respectively. Distributional differences quantified using the KS statistic were also observed in both cohorts, with mean *D* values of 0.0763 and 0.1080, respectively.

These findings are consistent with the statistical properties of single-value imputation. Replacing all missing observations in a variable with the same central value introduces an artificial concentration of observations at that value and can modify measures of dispersion and the shape of the completed-data distribution (Little and Rubin 2019; Rubin 1987). The present results illustrate that, although median substitution is computationally simple and leaves the variable median unchanged, it should not be regarded as a statistically neutral preprocessing step.

Changes in distributional and dispersion characteristics may be relevant for subsequent analyses that depend on these properties, including regression modelling, dimensionality reduction, and variable-selection procedures. However, because the true values of the naturally missing observations were unavailable, the departures observed in this study cannot be interpreted directly as estimation error or evidence that the resulting completed-data distributions are farther from the unknown true distributions. The magnitude and pattern of departure also differed across imputation strategies, which is considered in the following section.

### 4.2. Context from alternative imputation methods

The comparison with KNN and MICE provides additional context for interpreting the changes associated with median substitution. Across both cohorts, KNN showed smaller departures from the observed-data reference than median imputation for the principal univariate measures. Mean KS statistics were 0.0362 and 0.0436 for KNN, compared with 0.0763 and 0.1080 for median imputation, and mean absolute relative changes in the IQR were 10.74% and 11.50% for KNN compared with 26.19% and 27.60% for median imputation. KNN also showed relatively small departures in correlation structure. In the myocardial infarction cohort, it yielded the highest matrix correlation and the lowest RMSE and maximum absolute difference, although median imputation yielded a slightly lower MAE. These findings suggest that incorporating multivariate similarity between observations may reduce some of the changes associated with global single-value substitution, although the present design cannot establish whether greater similarity to the observed-data reference corresponds to more accurate recovery of the missing values.

Following appropriate specification of the imputation models, MICE/PMM showed the smallest departures from the observed-data reference for several univariate characteristics. Mean KS statistics were 0.0188 and 0.0091 in the lung transplantation and myocardial infarction cohorts, respectively, and mean absolute relative changes in the IQR were 3.14% and 1.66%. Changes in standard deviation were also smaller than those observed with median or KNN imputation. However, this pattern did not extend uniformly to the correlation structure. In the lung transplantation cohort, MICE showed larger departures from the observed-data correlation matrix according to several global metrics than median or KNN imputation. In the myocardial infarction cohort, MICE likewise showed a lower matrix correlation and higher MAE and RMSE than KNN, and a higher MAE and RMSE than median imputation. Thus, the relative behaviour of the methods depended on the statistical characteristic being evaluated.

MICE also differs fundamentally from median and KNN imputation in both purpose and implementation. Multiple imputation is primarily intended to account for uncertainty arising from missing values by generating multiple complete datasets and combining inferential estimates and their uncertainty using Rubin’s rules (Rubin 1987). Its implementation requires several analytical decisions, including specification of conditional imputation models, selection of appropriate predictors, choice of the number of imputations and iterations, and assessment of convergence and other diagnostic information. Consequently, the behaviour of MICE may be sensitive to model and predictor-matrix specification, particularly in datasets with many incomplete variables or limited information available for particular conditional models (Costantini et al. 2024; Deng et al. 2016; Kästner et al. 2026). The favourable univariate similarity observed with MICE/PMM in the present analysis should therefore be interpreted in the context of the specific, diagnostically assessed implementation used here and not as evidence of general superiority over simpler approaches.

KNN occupies a different methodological position. In the implementation used here, it generated a single completed dataset using multivariate similarity between patients, without requiring specification of a separate conditional model for each incomplete variable or subsequent pooling across multiple analyses. Its univariate departures generally fell between those observed with median substitution and MICE, while its correlation-structure metrics remained relatively close to the observed-data reference in both cohorts. These findings illustrate that a similarity-based single-imputation approach can produce different statistical changes from global single-value substitution. Nevertheless, KNN is not assumption-free: its results depend on choices such as the number of neighbours, distance metric, variable scaling, variables included in distance calculation, and the handling of previously imputed values. The present study did not evaluate alternative KNN specifications and therefore cannot establish its superiority over either median imputation or MICE.

More broadly, the differing patterns observed across univariate distributions and correlation structures illustrate that conclusions about an imputation method depend on the property being evaluated. Greater similarity to the observed marginal distribution does not necessarily imply greater similarity in multivariate relationships, and neither property establishes recovery of the unknown missing values. Comparative claims regarding imputation accuracy would require evaluation against known values, for example through repeated masking of observed data under prespecified missingness mechanisms.

### 4.3. Consistency across datasets

Several of the observed patterns were consistent across two independent cohorts that differed substantially in clinical domain, sample size, number of incomplete quantitative variables, and missing-data profiles. In particular, median imputation was associated with substantial changes in measures of dispersion in both datasets, with mean absolute relative changes in the IQR of 26.19% and 27.60% in the lung transplantation and myocardial infarction cohorts, respectively. Mean KS statistics were 0.0763 and 0.1080, respectively. The relative ordering of the three methods for these univariate measures was also consistent across cohorts: median imputation showed the largest departures from the observed-data reference, KNN showed intermediate departures, and MICE/PMM showed the smallest.

This consistency was less evident for the multivariate correlation structure. In the lung transplantation cohort, median imputation showed smaller global departures than KNN according to matrix correlation, MAE, and RMSE, although their maximum absolute differences were similar. In the myocardial infarction cohort, KNN showed the highest matrix correlation and the lowest RMSE and maximum absolute difference, whereas median imputation showed a slightly lower MAE. MICE did not consistently show the smallest departures for these metrics. The replication across cohorts therefore appears stronger for the univariate distributional characteristics evaluated here than for changes in correlation structure. Although the use of two clinically distinct datasets supports the reproducibility of several descriptive patterns, it does not establish their generalisability to other datasets, missingness mechanisms, or imputation settings.

### 4.4. Limitations

Several limitations should be considered when interpreting these findings. Most importantly, the true values of the naturally missing observations were unknown, and the available observed values were therefore used only as a descriptive reference. Similarity to this reference cannot be interpreted as imputation accuracy, because the observed values may represent a selected subset of the underlying complete-data distribution. Furthermore, although Little’s test provided evidence against MCAR in both cohorts, the observed data do not allow MAR and MNAR mechanisms to be distinguished. Direct assessment of imputation accuracy would require a design in which true values are known, such as repeated masking of observed values under prespecified missingness mechanisms.

**The evaluation was restricted to quantitative variables** with missing data, and each method was assessed using a specific implementation. KNN was evaluated with k = 5 using the Gower-based distance framework implemented in *VIM*, with range standardisation and previously imputed values allowed to contribute to subsequent distance calculations. MICE/PMM was evaluated using 20 imputations and 20 iterations with cohort-specific predictor matrices selected using quickpred(), with convergence and diagnostic information assessed. Alternative parameterisations of either method were not systematically evaluated; therefore, the findings should not be interpreted as general properties of KNN or MICE.

Finally, the observed-data correlation reference was based on pairwise-complete observations, meaning that individual coefficients may have been estimated from different and potentially selected subsets of patients. The study also focused on descriptive characteristics of completed datasets rather than downstream inferential or predictive performance. Regression bias, uncertainty, confidence-interval coverage, discrimination, and calibration were not evaluated, and MICE was not assessed within its primary inferential framework using Rubin’s-rule pooling. Consequently, the present findings should not be extrapolated directly to the relative performance of these methods for statistical inference or clinical prediction.

### 4.5. Implications and future directions

The present findings reinforce the view that imputation should be considered an analytical decision rather than a neutral data-cleaning step. Median substitution remains attractive because of its simplicity, transparency, and minimal computational requirements, but the changes observed in both cohorts indicate that this simplicity may be accompanied by appreciable changes in distributional and dispersion characteristics. The choice of an imputation strategy should therefore consider not only ease of implementation but also the statistical properties relevant to the intended analysis.

The alternative methods evaluated here illustrate different trade-offs. MICE/PMM produced the smallest departures from the observed-data reference for several univariate characteristics in the present implementation, but requires specification of appropriate imputation models and predictors, generation of multiple datasets, diagnostic assessment, and appropriate pooling when used for statistical inference. KNN showed generally intermediate univariate departures and relatively small changes in correlation structure while producing a single completed dataset through a comparatively straightforward procedure. These characteristics illustrate some of the practical and statistical differences between similarity-based single imputation and multiple-imputation approaches. However, neither these findings nor greater similarity to the observed-data reference establish superior imputation accuracy, and the choice between methods should remain dependent on the data structure, missingness process, and intended downstream analysis.

Future comparative studies should evaluate imputation methods against known values, for example by repeatedly masking observed data under prespecified missingness mechanisms. Such designs would allow direct assessment of imputation error and bias and could additionally examine the consequences of imputation for downstream estimation and prediction. For multiple imputations, evaluation of inferential properties such as bias, standard-error estimation, confidence-interval coverage, and efficiency after Rubin’s-rule pooling would provide information that cannot be obtained from the descriptive completed-data comparisons used in the present study.

## 5. Conclusions

Across two independent real-world clinical cohorts, median imputation was associated with consistent changes in univariate distributional characteristics, particularly in measures of dispersion. KNN and MICE/PMM produced different patterns of change: MICE showed the smallest departures from the observed-data reference for several univariate measures, whereas KNN showed intermediate univariate departures and relatively small changes in correlation structure. The relative patterns differed according to the statistical characteristic and cohort evaluated, and no method was uniformly closest to the observed-data reference across all metrics.

These findings reinforce that imputation should be regarded as an analytical decision rather than a neutral data-cleaning step. Median substitution offers simplicity and transparency, KNN provides a comparatively straightforward similarity-based alternative, and MICE offers a more comprehensive framework for incorporating missing-data uncertainty when appropriately specified and analysed. Method selection should therefore consider the structure of the data, the intended downstream analysis, and the methodological requirements of each approach. Because the true missing values were unknown, the present results describe changes relative to the observed data and should not be interpreted as evidence of comparative imputation accuracy.

## Declarations

### Ethical considerations

The study was conducted in accordance with the Declaration of Helsinki and was approved by the Comité de Ética de la Investigación con Medicamentos (CEIm) of the Hospital Universitari i Politècnic La Fe de Valencia (protocol number 2020-492-1; date of approval: 16 December 2020).

### Consent to participate

Patient consent was waived by the CEIm due to the retrospective design of the study and the use of fully anonymised clinical data. The myocardial infarction dataset is publicly available and does not require individual consent.

### Consent for publication

Not applicable. No individual person’s data in any form is included in this manuscript.

### Declaration of conflicting interests

The authors declare no potential conflicts of interest with respect to the research, authorship, and/or publication of this article.

### Funding

This research received no specific grant from any funding agency in the public, commercial, or not-for-profit sectors.

### Data availability statement

The lung transplantation dataset is available from the corresponding author on reasonable request, subject to institutional and data-protection restrictions. The acute myocardial infarction dataset is publicly available from the UCI Machine Learning Repository (https://doi.org/10.24432/C53P5M).

### Author contributions

Conceptualisation: C.A.G. and K.D.A.Q.; Methodology: K.D.A.Q. and C.A.G.; Software: K.D.A.Q.; Formal analysis: K.D.A.Q. and C.A.G.; Investigation: K.D.A.Q., A.F.B. and C.J.A.; Resources: A.F.B. and C.J.A.; Data curation: K.D.A.Q.; Writing (original draft): K.D.A.Q. and C.A.G.; Writing (review and editing): all authors; Visualisation: K.D.A.Q.; Supervision: C.A.G. All authors have read and agreed to the published version of the manuscript.

## Acknowledgments

During the preparation of this manuscript, the authors used ChatGPT (OpenAI; GPT-5.6) to assist with language editing and formatting for journal submission. The authors reviewed and edited all AI-assisted output and take full responsibility for the content of this publication.

## Supplementary Material

**Supplementary Table S1.** Missing data profile of quantitative variables included in the imputation analysis (lung transplantation cohort).

| **Variable** | **Total N** | **Observed, n** | **Missing, n** | **Missing (%)** |
|---|---|---|---|---|
| Pulmonary artery systolic pressure (echo) | 408 | 90 | 318 | 77.94 |
| Functional ischemia time (min) | 408 | 126 | 282 | 69.12 |
| Warm ischemia time (min) | 408 | 127 | 281 | 68.87 |
| Left ventricular ejection fraction (%) | 408 | 185 | 223 | 54.66 |
| TAPSE (mm) | 408 | 195 | 213 | 52.21 |
| Intraoperative ECLS duration (min) | 408 | 200 | 208 | 50.98 |
| Total lung capacity (L) | 408 | 242 | 166 | 40.69 |
| Pulmonary vascular resistance index | 408 | 259 | 149 | 36.52 |
| Cardiac output (L/min) | 408 | 280 | 128 | 31.37 |
| Cardiac index (L/min/m<sup>2</sup>) | 408 | 280 | 128 | 31.37 |
| Pulmonary capillary wedge pressure (mmHg) | 408 | 307 | 101 | 24.75 |
| Pulmonary artery diastolic pressure (mmHg) | 408 | 320 | 88 | 21.57 |
| Pulmonary artery systolic pressure (mmHg) | 408 | 323 | 85 | 20.83 |
| Pulmonary vascular resistance (WU) | 408 | 327 | 81 | 19.85 |
| DLCO predicted (%) | 408 | 328 | 80 | 19.61 |
| Mean pulmonary artery pressure (mmHg) | 408 | 341 | 67 | 16.42 |
| FVC at 1 year (%) | 408 | 355 | 53 | 12.99 |
| FEV1 at 1 year (%) | 408 | 355 | 53 | 12.99 |
| Baseline lactate (mmol/L) | 408 | 356 | 52 | 12.75 |
| Lactate at 72 h (mmol/L) | 408 | 359 | 49 | 12.01 |
| FVC at 6 months (%) | 408 | 362 | 46 | 11.27 |
| FEV1 at 6 months (%) | 408 | 362 | 46 | 11.27 |
| 6MWT predicted value (%) | 408 | 367 | 41 | 10.05 |
| Number of readmissions | 408 | 372 | 36 | 8.82 |
| Time to chronic rejection (months) | 408 | 375 | 33 | 8.09 |
| Arterial pH | 408 | 377 | 31 | 7.60 |
| Arterial pCO<sub>2</sub> (mmHg) | 408 | 378 | 30 | 7.35 |
| Baseline oxygen saturation (%) | 408 | 380 | 28 | 6.86 |
| Final oxygen saturation (%) | 408 | 380 | 28 | 6.86 |
| Oxygen desaturation (%) | 408 | 380 | 28 | 6.86 |
| 6-minute walk distance (m) | 408 | 382 | 26 | 6.37 |
| Estimated GFR (mL/min/1.73 m<sup>2</sup>) | 408 | 394 | 14 | 3.43 |
| TLC mismatch | 408 | 394 | 14 | 3.43 |
| Right lung perfusion (%) | 408 | 395 | 13 | 3.19 |
| Left lung perfusion (%) | 408 | 395 | 13 | 3.19 |
| Perfusion difference (%) | 408 | 395 | 13 | 3.19 |
| Donor intubation time (h) | 408 | 396 | 12 | 2.94 |
| Creatinine at 72 h (mg/dL) | 408 | 396 | 12 | 2.94 |
| eGFR at 72 h (mL/min/1.73 m<sup>2</sup>) | 408 | 396 | 12 | 2.94 |
| Baseline FVC (%) | 408 | 400 | 8 | 1.96 |
| Baseline FEV1 (%) | 408 | 401 | 7 | 1.72 |
| Donor height (cm) | 408 | 401 | 7 | 1.72 |
| Donor BMI (kg/m<sup>2</sup>) | 408 | 401 | 7 | 1.72 |
| Donor weight (kg) | 408 | 403 | 5 | 1.23 |
| Lactate at 48 h (mmol/L) | 408 | 404 | 4 | 0.98 |
| Creatinine at 24 h (mg/dL) | 408 | 406 | 2 | 0.49 |
| eGFR at 24 h (mL/min/1.73 m<sup>2</sup>) | 408 | 406 | 2 | 0.49 |
| Creatinine at 48 h (mg/dL) | 408 | 406 | 2 | 0.49 |
| eGFR at 48 h (mL/min/1.73 m<sup>2</sup>) | 408 | 406 | 2 | 0.49 |
| Baseline creatinine (mg/dL) | 408 | 407 | 1 | 0.25 |
| Donor PaO<sub>2</sub>/FiO<sub>2</sub> ratio | 408 | 407 | 1 | 0.25 |
| Total surgery time (min) | 408 | 407 | 1 | 0.25 |

*Only quantitative variables with at least one missing value are shown. Quantitative variables with >80% missingness were excluded from the imputation analysis. Patient identifiers were excluded during preprocessing. N, number of observations.*

**Supplementary Table S2.** Missing data profile of quantitative variables included in the imputation analysis in the myocardial infarction cohort.

| **Variable** | **Total N** | **Observed, n** | **Missing, n** | **Missing (%)** |
|---|---|---|---|---|
| Systolic BP at first medical contact | 1700 | 624 | 1076 | 63.29 |
| Diastolic BP at first medical contact | 1700 | 624 | 1076 | 63.29 |
| Serum sodium | 1700 | 1326 | 374 | 22.00 |
| Serum potassium | 1700 | 1335 | 365 | 21.47 |
| AST | 1700 | 1410 | 290 | 17.06 |
| ALT | 1700 | 1415 | 285 | 16.76 |
| Diastolic BP at ICU admission | 1700 | 1443 | 257 | 15.12 |
| Systolic BP at ICU admission | 1700 | 1444 | 256 | 15.06 |
| ESR | 1700 | 1516 | 184 | 10.82 |
| White blood cell count | 1700 | 1587 | 113 | 6.65 |
| Age | 1700 | 1692 | 8 | 0.47 |

## Notes

### Competing Interest Statement

The authors have declared no competing interest.

### Author Declarations

The Comite de Etica de la Investigacion con Medicamentos (CEIm) of the Hospital Universitari i Politecnic La Fe, Valencia, Spain, gave ethical approval for this work (protocol number 2020-492-1; approval date 16 December 2020). Patient consent was waived by the CEIm due to the retrospective design of the study and the use of fully anonymised clinical data. The acute myocardial infarction dataset is publicly available from the UCI Machine Learning Repository and does not require additional ethical approval.

